# Wavelet Sub-band Representation and Gating for Sinonasal CT Segmentation: A Controlled Evaluation

**DOI:** 10.64898/2026.12.17.26370722

**Authors:** Yu-Chen Chen, Jou-Yu Hou, Shu-Yen Wan

**Affiliations:** Department of Information Management, Chang Gung University, Taoyuan 33302, Taiwan

**Keywords:** Sinonasal segmentation, wavelet transform, frequency gating, limited training data, nnU-Net

## Abstract

We ask what wavelet sub-band representation and sub-band gating contribute to three-dimensional sinonasal computed tomography segmentation, using two complementary designs on the public NasalSeg dataset (130 volumes, one merged foreground label). Framework A adds a 24-sub-band wavelet branch, energy-conditioned gating and a boundary loss to the bottleneck of nnU-Net. With full training data, it raised the Dice score from 95.59% to 95.78% (single runs). With about 19% fewer training cases, it reached 95.76% versus 92.88% for nnU-Net, and all 20 test cases improved. The common base without gating or boundary loss reached the same 95.76% (difference from WaveGate +0.006 percentage points), so the gain lies in the shared wavelet and attention modules rather than in gating or boundary supervision. The Nadeau–Bengio-corrected fold-level test gave *p* = 0.064, whereas the case-level and mixed-effects intervals excluded zero. Framework B compared static and sample-adaptive gating over three seeds. The model-space Dice difference was +0.017 pp (95% CI −0.006 to +0.040). Corrected native-space analyses also showed no detectable additional benefit. The frameworks use different backbones and are not directly compared.

## I. Introduction

Three-dimensional segmentation of the nasal cavity and paranasal sinuses supports diagnosis and surgical planning, but thin bony walls and scarce expert annotations make it hard; the public NasalSeg benchmark has only 130 volumes [1]. Self-configuring nnU-Net is a strong spatial-domain baseline [2, 3]. Wavelet features describe global structure and local directional change [4–6], and channel gating in the spirit of squeeze-and-excitation [7, 8] suggests reweighting wavelet sub-bands.

We ask one question: *what do wavelet sub-band representations and sub-band gating contribute to sinonasal CT segmentation?* Two designs answer it. **RQ-A** (Framework A): how does WaveGate, a wavelet extension of nnU-Net, compare with nnU-Net under full and reduced training data? **RQ-B** (Framework B): does per-sample gating beat shared static gating inside a fixed backbone? The frameworks differ in backbone, training and metric space, so they are read together only descriptively. Related sinonasal studies use spatial 3D U-Nets [9–11]; to our knowledge frequency components have not been examined for this anatomy.

## II. Methods

### A. Framework A: WaveGate on nnU-Net

At the 320 × 16 × 4 × 4 bottleneck of nnU-Net (3d_fullres), a single-level 3D discrete wavelet transform with db1, db2 and db4 yields 24 sub-bands *W*_*m,k*_ (*m* ∈ {1, 2, 3} bases, *k* ∈ {1..8} low/high combinations). Each sub-band passes through its own 1×1×1 convolution and trilinear upsampling. Because the plane is only 4 × 4, a db4 output is about 8×2×2 and padding-dominated, so the branch is a structured multi-basis filter bank rather than a strict spectral partition. Spatial features *X*_*s*_ and frequency features *X*_*f*_ exchange information by bidirectional scaled dot-product attention [12], 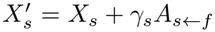 and 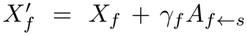, and an adaptive router forms 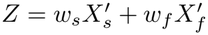. Zero-initialised residual scales delay, but do not block, gradient flow into the attention projections [13]; initialising *γ* at 0.1 raised Dice from 95.50% to 95.71% in one run, giving the common base v2. *A-X1 (dynamic gating)*. For each sub-band feature *F*_*k*_, the mean and standard deviation of 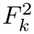 over channels and positions form *s* = log(1 + [*µ*_1_, *σ*_1_, …, *µ*_24_, *σ*_24_]) ∈ ℝ ^48^; a 48–48–24 MLP (3,528 parameters) gives gates *g* = *σ*(MLP(*s*)), applied as *F*_*k*_ ← *g*_*k*_*F*_*k*_. *A-X2 (boundary loss)*. A signed-distance boundary term [14] at the finest decoder scale is added to the Dice and cross-entropy loss, ℒ= ℒ_DC+CE_ + *λ*_*b*_(*t*) | Ω| ^−1^ ∑_*p*_ *ϕ*_*G*_(*p*)*s*_*θ*_(*p*), with *λ*_*b*_ = 0.2 min(*t/*60, 1). It is used only in training. WaveGate (A-X3) combines v2, X1 and X2: 32.57 M versus 30.46 M parameters (+6.9%).

### B. Framework B: static versus sample-adaptive gating

Inside AFS-DSN Lite (B1) [6], gates act on the 24 raw sub-bands after the transform. *Static* learns one parameter per sub-band, *g* = 1 + tanh(*α*) ∈ (0, 2)^24^. *Sample-Adaptive* adds a linear head on the standardised log mean absolute coefficient *z*_*s*_(*x*) of each case, *g*(*x*) = 1 + tanh(*α* + *Az*_*s*_(*x*) + *b*), which costs 600 parameters. Standardising statistics come only from the 91 training cases of the same seed.

## III. Experimental Setup

### Data

NasalSeg [1]: 130 CT volumes, five labels merged into one foreground; 20 fixed test cases and 110 development cases. Framework A full-data training uses 91/19 train/validation cases; the reduced setting uses three disjoint folds with 73, 73 and 74 training cases (≈19% fewer). Framework B uses one fixed 91/19/20 split and seeds 42, 123 and 2026. **Training**. Framework A: 120 epochs of 250 iterations, SGD (momentum 0.99), 128^3^ patches, batch 2, final checkpoint, no fixed seed, one run per configuration; nnU-Net was trained with the same schedule (the nnU-Net default is 1000 epochs). Framework B: AdamW, four-stage 40/30/30/20 schedule, images resized to 128^3^. **Statistics**. Framework A reports native-space Dice and average surface distance (ASD). Full-data tests are paired *t*-tests with Holm correction [15]. For reduced data, the Nadeau–Bengio-corrected fold-level test [16, 17] is the primary, conservative inference; mixed-effects, case-clustered and sign tests are secondary and reuse the same 20 cases. Framework B retained model-space Dice, seed-level *t* intervals (*n* = 3), and a −1 pp margin against B1; direct gating comparisons were exploratory. A post hoc correction used nearest-exact restoration for native secondary metrics, leaving checkpoints and training preprocessing unchanged (Supplement S1).

## IV. Results

### A. RQ-A: value of the wavelet branch

#### Full data

WaveGate reached Dice 95.78 *±* 1.07% versus 95.59 *±* 1.06% for nnU-Net (+0.19 pp, Holm *p* = 0.0039) and lowered ASD from 0.2516 to 0.2348 mm (Table 1). The common base v2 gave +0.12 pp. These differences come from single runs.

**Table 1.** Framework A (Dice %, mean over 20 test cases; Δ vs. nnU-Net in percentage points)

|  | nnU-Net | v2 | A-X1 / A-X2 | WaveGate |
|---|---|---|---|---|
| Full data | 95.59 | 95.71 | 95.76 / 95.77 | 95.78 |
| Δ | – | +0.12 | +0.17 / +0.18 | +0.19 |
| Reduced data | 92.88 | 95.76 | 95.75 / 95.75 | 95.76 |
| Δ | – | +2.89 | +2.87 / +2.87 | +2.88 |

#### Reduced data

Across the three folds nnU-Net averaged 92.88% (fold SD 0.88 pp; fold values 92.94, 93.72, 91.97) and WaveGate 95.76% (SD 0.04 pp; 95.74, 95.80, 95.72), a gain of +2.88 pp, with ASD falling from 0.420 to 0.237 mm. The corrected fold-level *p* was 0.064 (uncorrected 0.027); the mixed-effects interval was [2.12, 3.64] pp and the case-clustered interval [1.80, 3.96] pp. WaveGate was higher in all 60 case×fold comparisons and all 20 fold-averaged cases (sign test *p* = 1.9 × 10^−6^). The gains are right-skewed: median +2.13 pp (interquartile range 1.77–2.86), and +2.08 pp for the mean after dropping the three largest gains (Fig. 3). The gain correlates with baseline weakness (*r* = −0.92). The common base v2, without gating or boundary loss, reached 95.76% (+2.89 pp over nnU-Net; fold means 95.70, 95.80, 95.78; ASD 0.237 mm) and was higher than nnU-Net in all 60 case × fold comparisons. Against WaveGate the mean difference was +0.006 pp (fold differences −0.04, 0.00, +0.06; Wilcoxon *p* = 0.35; bootstrap interval [−0.02, 0.04] pp), so A-X1, A-X2 and WaveGate added nothing detectable over v2. The gain therefore lies in the shared wavelet, attention and router modules. Dynamic gates varied between 0.458 and 0.541 across sub-bands, with cross-case SD ≤ 3.5 × 10^−4^, i.e. near-constant scalings.

**Figure 1.**
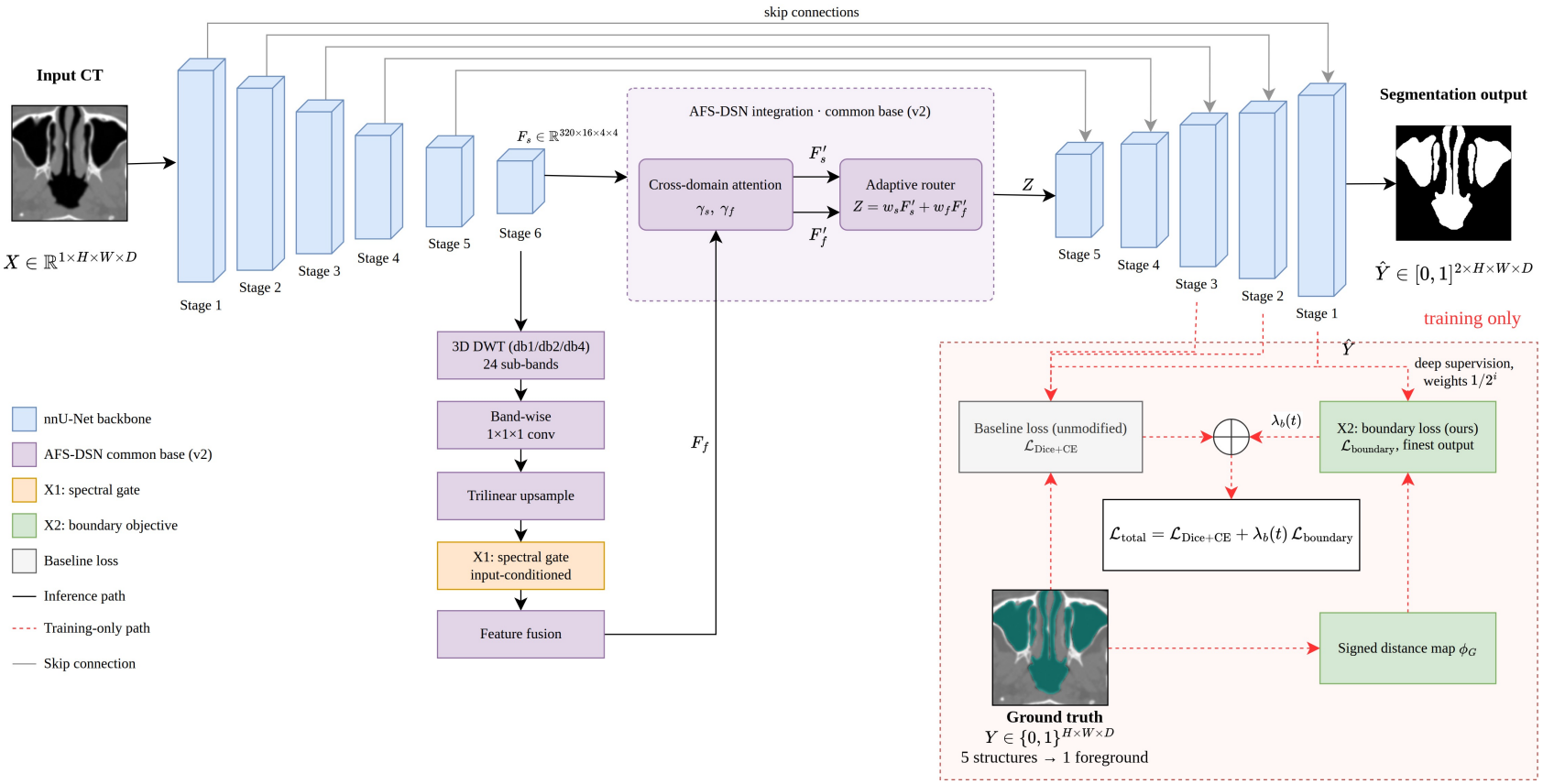
WaveGate in Framework A. The nnU-Net bottleneck feeds a multi-basis wavelet branch and a spatial path; cross-domain attention and an adaptive router fuse them (common base v2). X1 is energy-conditioned gating; X2 is a boundary loss used only in training.

**Figure 2.**
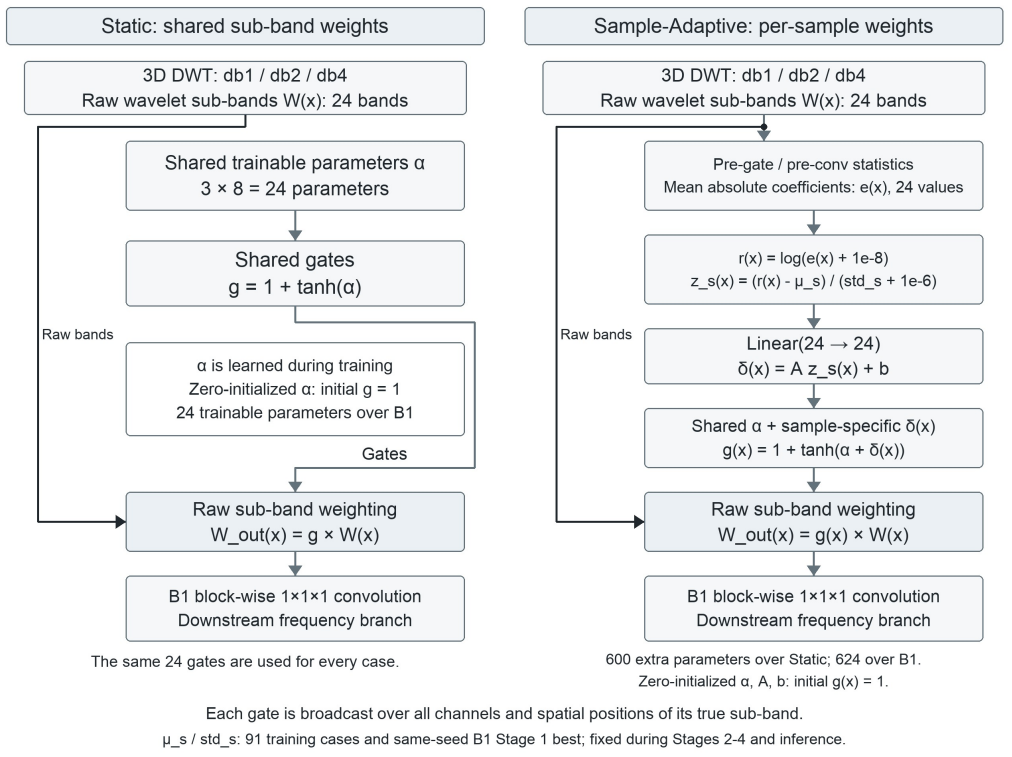
Framework B: independent Static and Sample-Adaptive gating flows. Raw wavelet coefficients bypass the weight-generation branch and are multiplied by the gates before the existing block-wise convolutions.

**Figure 3.**
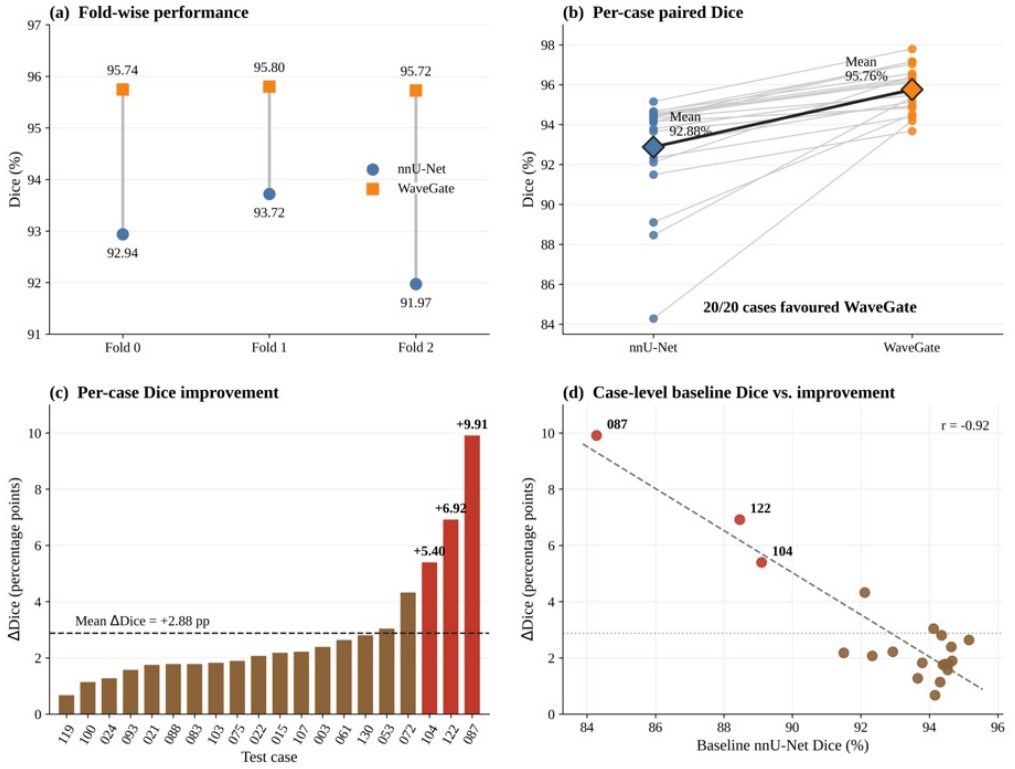
Framework A, reduced data. (a) Fold means; (b) paired case Dice; (c) improvement per case; (d) baseline Dice versus improvement (*r* = −0.92, descriptive).

### B. RQ-B: value of gating refinement

Across three seeds, model-space Dice was 94.578%, 94.561% and 94.578% for B1, Static and Sample-Adaptive, respectively (Table 3). Both variants met the permissive −1 pp non-inferiority criterion, which does not establish equivalence. Corrected native-space Dice was 91.304%, 91.280% and 91.293%. Static minus B1 was −0.0233 pp (95% CI [−0.0377, −0.0090]). Sample-Adaptive minus Static was +0.0123 pp (95% CI [−0.0411, +0.0657]); its HD95 and ASD intervals also included zero. These post hoc native-space intervals were unadjusted (Supplement S1).

**Table 2.** Framework A reduced data, by fold (Dice %, mean ± SD over 20 test cases)

| Fold | Train | nnU-Net | v2 | WaveGate | Δ<sub>WG</sub> |
|---|---|---|---|---|---|
| 0 | 73 | 92.94 ± 2.47 | 95.70 ± 1.12 | 95.74 ± 1.10 | +2.81 |
| 1 | 73 | 93.72 ± 1.49 | 95.80 ± 1.15 | 95.80 ± 1.17 | +2.08 |
| 2 | 74 | 91.97 ± 5.04 | 95.78 | 95.72 ± 1.16 | +3.75 |
| Mean | 73.3 | 92.88 (SD 0.88) | 95.76 (SD 0.05) | 95.76 (SD 0.04) | +2.88 |

**Table 3.**
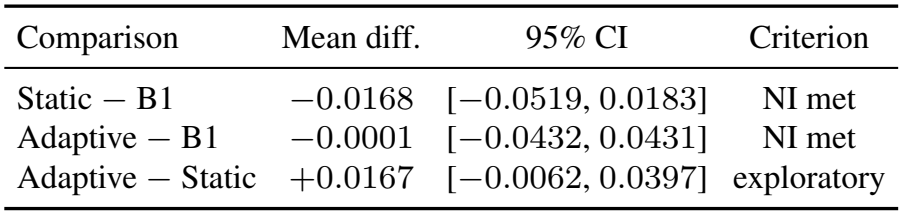
Framework B primary model-space Dice differences (pp; three seeds; 95% CI)

### C. Joint reading

In Framework A, adding gating, boundary loss or both to v2 changed full-data Dice by at most 0.07 pp, and v2, A-X1, A-X2 and WaveGate gained equally under reduced data (+2.87 to +2.89 pp). In Framework B, sample-adaptive gating did not differ detectably from static gating. Both observations are consistent with finer gating adding little attributable benefit beyond the shared wavelet and attention components.

## V. Discussion

### What the data show

With reduced training data, all 20 test cases improved, and the improvement was largest where nnU-Net was weakest. The case-level analyses, the mixed-effects interval and the case-clustered interval all exclude zero; the Nadeau–Bengio-corrected fold-level test, which accounts for overlap between training sets, gave *p* = 0.064. The data thus establish the direction of the improvement in these 20 cases, and its size is estimated within [1.80, 3.96] pp. The near-constant gates (0.458–0.541, close to the neutral value 0.5) and the Framework B contrast are consistent with limited incremental benefit from sample conditioning. They do not establish equivalence between the gating designs. The two frameworks differ in backbone and protocol, so these readings are descriptive.

### Next experiments

Repeated seeds with the default 1000-epoch schedule, additional reduction ratios, additional baselines and a common-backbone comparison of the gating designs would extend these results.

### Ethics

This study analysed only the public, de-identified NasalSeg dataset [1]; its collection was approved by the Institutional Review Board of Huashan Hospital, Fudan University (No. KY2024-1345), with consent waived, and no new patient data were collected.

## Data availability

NasalSeg is available at https://doi.org/10.5281/zenodo.13893419. The three-fold splits, trained checkpoints and evaluation code are available from the corresponding author on reasonable request.

## Competing interests

The authors declare no competing interests.

## Author contributions (CRediT)

Y.-C. Chen (Framework A): conceptualization, methodology, software, formal analysis, investigation, validation, visualization, writing—original draft. J.-Y. Hou (Framework B): methodology, software, formal analysis, investigation, validation, visualization, writing—original draft. S.-Y. Wan: conceptualization, methodology, supervision, validation, writing—review and editing, funding acquisition.

## Acknowledgment

The authors thank the creators of the NasalSeg dataset for making it publicly available.

## VI. Limitations and Conclusion

### Limitations

(i) Framework A models were each trained once, without a fixed seed, for 120 epochs; the nnU-Net default is 1000. (ii) WaveGate adds 2.11 M parameters (+6.9%) and trains about 20 times slower; inference time and memory were not measured. (iii) One reduction ratio (about 19%) was tested. (iv) Labels were merged into one foreground; HD95 was not reported for Framework A; nnU-Net is the only comparator. (v) The frameworks differ in backbone, training and metric spaces (corrected B native Dice: 91.3%; model-space: 94.6%), so scores are not compared.

### Conclusion

On NasalSeg, wavelet-augmented nnU-Net improved Dice by 0.19 pp with full data and by 2.88 pp with about 19% fewer training cases, and every test case improved in the reduced-data setting. The common base v2 reached the same Dice as WaveGate, so the gain lies in the shared wavelet, attention and router modules; gating/boundary loss in A and sample conditioning in B added no detectable benefit.

## Supplement S1. Framework B native-space re-evaluation

### S1.1 Restoration correction and analysis

This post hoc correction changes only the restoration of the existing argmax masks to the image-authority native array dimensions: PyTorch nearest was replaced by nearest-exact, using voxel-center sampling. The same nine Stage 4 best checkpoints, seeds (42, 123 and 2026), 20 test cases, native Dice formula and surface-distance definitions were retained. Training preprocessing and the original model-space primary analysis were not changed. B1 and Static used the four-stage 40/30/30/20-epoch schedule; Sample-Adaptive adopted the same-seed B1 Stage 1 and trained Stages 2–4 for 80 further epochs.

Inference used CPU with bounded convolution workspaces. Old results were reproduced before accepting corrected metrics (maximum absolute Dice discrepancy 7.17 × 10^−6^; primary model-space discrepancy 3.48 × 10^−6^; native distance discrepancies below 10^−4^ mm). Original code, checkpoints and result files were preserved and hash-checked. All 180 model-seed-case predictions were retained.

**Table S1.**
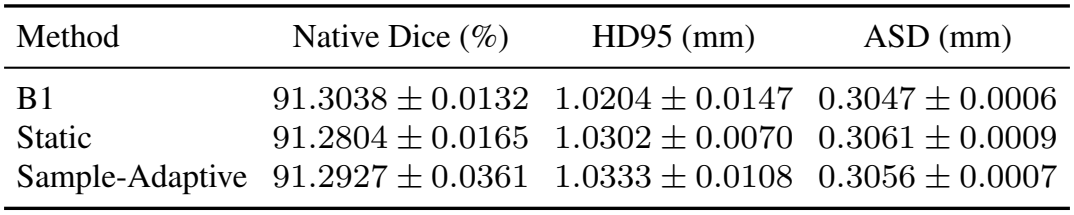
Corrected native-space endpoints (mean ± sample SD of three seed means).

| Method | Native Dice (%) | HD95 (mm) | ASD (mm) |
|---|---|---|---|
| B1 | 91.3038 ± 0.0132 | 1.0204 ± 0.0147 | 0.3047 ± 0.0006 |
| Static | 91.2804 ± 0.0165 | 1.0302 ± 0.0070 | 0.3061 ± 0.0009 |
| Sample-Adaptive | 91.2927 ± 0.0361 | 1.0333 ± 0.0108 | 0.3056 ± 0.0007 |

**Table S2.** Corrected native-space paired differences and unadjusted 95% *t* intervals.

| Comparison | Endpoint | Mean difference | 95% CI |
|---|---|---|---|
| Static − B1 | Dice (pp) | −0.0233 | [−0.0377, −0.0090] |
| Static − B1 | HD95 (mm) | +0.0098 | [−0.0122, +0.0317] |
| Static − B1 | ASD (mm) | +0.0014 | [−0.0004, +0.0032] |
| Adaptive − B1 | Dice (pp) | −0.0111 | [−0.0680, +0.0459] |
| Adaptive − B1 | HD95 (mm) | +0.0129 | [−0.0242, +0.0501] |
| Adaptive − B1 | ASD (mm) | +0.0009 | [−0.0011, +0.0030] |
| Adaptive − Static | Dice (pp) | +0.0123 | [−0.0411, +0.0657] |
| Adaptive − Static | HD95 (mm) | +0.0032 | [−0.0299, +0.0362] |
| Adaptive − Static | ASD (mm) | −0.0005 | [−0.0017, +0.0007] |

Each method-minus-reference difference was averaged over the same 20 cases within each seed; inference used three paired seed-level differences (df = 2). The repeated cases were not treated as 60 independent patients. Positive Dice differences and negative distance differences favor the first method. These corrected secondary analyses were post hoc and unadjusted; the original model-space non-inferiority analysis was retained separately.

### S1.2 Interpretation and remaining limitations

Sample-Adaptive versus Static showed no detectable additional benefit in corrected native Dice, HD95 or ASD. Static versus B1 showed a small negative native-Dice difference (−0.0233 pp; 95% CI [−0.0377, −0.0090]); this unadjusted finding does not establish clinical deterioration. Training labels still use legacy-nearest resizing, so this correction does not resolve the training-grid discrepancy. P100 retains the original raw-index correspondence policy despite mismatched image/label header directions and origins; no header-driven flip was applied. Cross-framework scores remain non-comparable.

## Notes

This work was supported in part by the National Science and Technology Council (NSTC), Taiwan, under Grant NSTC-114-2813-C-182-053-E.

### Competing Interest Statement

The authors have declared no competing interest.

### Author Declarations

The study used ONLY openly available human data that were originally located at: the NasalSeg dataset (Zhang et al., Scientific Data 2024; 130 de-identified sinonasal CT volumes), publicly downloadable from Zenodo without application or registration at https://doi.org/10.5281/zenodo.13893419. The data were openly available before the initiation of this study.

## References

[1] Y. Zhang et al., “NasalSeg: A dataset for automatic segmentation of nasal cavity and paranasal sinuses from 3D CT images,” Sci. Data, vol. 11, p. 1329, 2024.

[2] F. Isensee et al., “nnU-Net: A self-configuring method for deep learning-based biomedical image segmentation,” Nature Methods, vol. 18, no. 2, pp. 203–211, 2021.

[3] F. Isensee et al., “nnU-Net revisited: A call for rigorous validation in 3D medical image segmentation,” in Proc. MICCAI, 2024; arXiv:2404.09556.

[4] S. G. Mallat, “A theory for multiresolution signal decomposition: The wavelet representation,” IEEE Trans. Pattern Anal. Mach. Intell., vol. 11, no. 7, pp. 674–693, Jul. 1989.

[5] Y. Zhou et al., “XNet: Wavelet-based low and high frequency fusion networks for fully- and semi-supervised semantic segmentation of biomedical images,” in Proc. IEEE/CVF ICCV, 2023, pp. 21085–21096.

[6] S.-Y. Wan and W.-Y. Chen, “Adaptive frequency-spatial dual-stream network (AFS-DSN) for nasal and paranasal sinus CT segmentation,” IEEE Access, vol. 14, pp. 68720–68737, 2026.

[7] J. Hu, L. Shen, and G. Sun, “Squeeze-and-excitation networks,” in Proc. IEEE/CVF CVPR, 2018, pp. 7132–7141.

[8] Z. Qin, P. Zhang, F. Wu, and X. Li, “FcaNet: Frequency channel attention networks,” in Proc. IEEE/CVF ICCV, 2021.

[9] O. Ronneberger, P. Fischer, and T. Brox, “U-Net: Convolutional networks for biomedical image segmentation,” in Proc. MICCAI, 2015, pp. 234–241.

[10] J. Whangbo et al., “Deep learning-based multi-class segmentation of the paranasal sinuses of sinusitis patients based on computed tomographic images,” Sensors, vol. 24, no. 6, p. 1933, 2024.

[11] Y. Wang et al., “Deep learning-based fully automatic segmentation of the paranasal sinuses in chronic rhinosinusitis patients using computed tomographic images,” IEEE Access, vol. 13, pp. 16444–16454, 2025.

[12] A. Vaswani et al., “Attention is all you need,” in Proc. NeurIPS, 2017.

[13] T. Bachlechner et al., “ReZero is all you need: Fast convergence at large depth,” in Proc. UAI, PMLR 161, 2021, pp. 1352–1361.

[14] H. Kervadec et al., “Boundary loss for highly unbalanced segmentation,” Med. Image Anal., vol. 67, p. 101851, 2021.

[15] S. Holm, “A simple sequentially rejective multiple test procedure,” Scand. J. Statist., vol. 6, no. 2, pp. 65–70, 1979.

[16] C. Nadeau and Y. Bengio, “Inference for the generalization error,” Mach. Learn., vol. 52, no. 3, pp. 239–281, 2003.

[17] G. Varoquaux, “Cross-validation failure: Small sample sizes lead to large error bars,” NeuroImage, vol. 180, pp. 68–77, 2018.

